# Does environmental volunteering improve well-being through social connectedness or physical activity? A within-person mediation pilot study in adults with obesity

**DOI:** 10.64898/2026.12.23.26371398

**Authors:** Paul Calleja, Joren Buekers, Natalie M. Yarish, Ahmed Jérôme Romain, Pauline Caille, Carolina Temporão, Ujué Fresán, Daniel Cauchi, Tarik Benmarhnia, Guillaume Chevance

## Abstract

**Introduction:** Environmental volunteering (EV) may benefit both human and planetary health, but how it improves well-being remains unclear. Whether benefits stem mainly from physical activity or from social connectedness matters for program design.

**Methods:** In a replicated single-case study, eight Maltese adults with obesity and low-to-moderate mental well-being took part in a three-month EV program, providing 794 person-days of daily well-being, social connectedness (0–10 scales) and step-count data, complemented by post-intervention interviews. Person-specific autoregressive models were pooled by random-effects meta-analysis, and a 1-1-1 multilevel mediation model partitioned the EV–well-being association into same-day step-count and social-connectedness pathways.

**Results:** EV-session days were associated with higher well-being (+0.80, 95% CI [0.51, 1.08]) and social connectedness (+0.64 [0.46, 0.81]), consistently across participants, whereas the step-count increase was heterogeneous and non-significant (+1,063 [−8, 2,134]) and was followed by a consistent next-day decrease (−746 [−1,143, −350]). The well-being association was carried mainly by social connectedness (indirect effect +0.63 [0.30, 0.95]) and, more modestly, by step count (+0.09 [0.01, 0.19]). Qualitative interviews performed post-intervention emphasized sense of belonging and identified nature connectedness as an additional candidate pathway, while physical activity was described more as a by-product of EV.

**Conclusion:** This pilot offers initial evidence that EV benefits are already felt on the day of volunteering and are carried mainly by social connectedness. It also points to nature connectedness as a promising pathway to test future confirmatory studies.

## 1. Introduction

As climate change and environmental degradation intensify alongside the rising burden of non-communicable diseases and poor mental health [1,2], interventions that benefit both the environment and human health have become a public health and sustainability priority [3,4]. Environmental volunteering (EV), defined as unpaid participation in conservation activities such as tree planting, sowing, weeding or habitat restoration, is a promising candidate [5]. EV has been associated with improved mental well-being, positive affect, life satisfaction and a sense of meaning [5–8], and a meta-analysis of nature prescriptions, including EV and outdoor activity programs, reported improvements in several health outcomes, such as blood pressure, depression and anxiety scores [9].

However, how EV produces these benefits, i.e., the mediators, remains unclear. Plausible pathways include psychological restoration, increased physical activity and social connection [10], but evidence mostly comes from cross-sectional surveys, qualitative interviews and pre-post assessments [5,7,8,11–18], with a scarcity of studies quantifying which pathway carries the benefit. This matters for program design as EV acting mainly through physical activity could be prescribed and monitored like exercise interventions, for example, by targeting session intensity [19], whereas EV acting mainly through social connection would align with social prescribing [20].

Since EV is delivered in discrete, time-bounded sessions, its effects and the mechanisms carrying them should first be visible on the days people volunteer. Yet available studies typically assess outcomes only before and after a program [5,7,8,11–18], which captures net change over weeks or months but misses the session-to-session fluctuations through which benefits may build up or fade. Intensive longitudinal designs can capture these day-to-day, within-person processes by repeatedly measuring EV exposure, candidate mediators and outcomes at a common daily timescale [21], while qualitative interviews can triangulate the pathways participants themselves emphasize [22].

Malta offers a strong test case for these questions since it is a Mediterranean climate-change hotspot [23–26] with one of Europe’s highest adult obesity prevalences [27] and signs of mental health strain, including increasing loneliness and psychiatric admissions [28,29], so environmental and health goals need to converge. Adults living with obesity and low mental well-being are also a population in which both candidate pathways have room to operate, as they often face specific barriers to physical activity and social participation [30,31]. We therefore applied this mixed-methods approach to a three-month EV program for Maltese adults living with obesity and self-reporting low-to-moderate well-being at recruitment.

In this pilot, we assessed (i) whether EV-session days were associated with better well-being, social connectedness and step count on the same day, whether these associations persisted to the next day or across the program, and how consistent they were across individuals; (ii) whether the same day EV–well-being association was mediated more by social connectedness or by step count; and (iii) how these patterns mapped onto participants’ qualitative interview accounts. The study aims to generate hypotheses for confirmatory work rather than establish causal mechanisms, justifying its pilot status; the program’s feasibility has been reported elsewhere [32].

## 2. Methods

### 2.1. Ethical approval

The study received ethical approval from the Research Ethics Committee of the Faculty of Health Sciences, University of Malta, in December 2023 (reference FHS-2023-00234). Written informed consent was obtained from each participant at the baseline visit, before any study procedures began. The study complied with all applicable local regulations. All participants also consented to the publication of their data, and their anonymity was maintained throughout.

### 2.2. Study design and participants

We used an intensive longitudinal idiographic design replicated across eight participants, with daily measurement of well-being, social connectedness and step count throughout a 3-month EV program (Figure S1 in supplementary material), yielding 794 person-days (95–100 assessments per participant spread across the 3-month follow-up). Eleven participants were recruited of whom eight completed the intervention and were included in the primary analysis. Three withdrew before meeting the prespecified completion criterion. Reasons for withdrawal (i.e., mobility difficulties, loss of interest) are documented in detail in the companion paper [32]. The final analytic sample comprised eight adults from the Maltese community with obesity (BMI ≥ 30 kg/m²) and low-to-moderate mental well-being, defined as not flourishing (i.e., languishing or moderate) on the 14-item Mental Health Continuum–Short Form (MHC-SF) [33]. All eight participants were classified as moderate. Two participants reported taking psychotropic medication. Participant characteristics are displayed in the results section and in supplemental material (Table S4).

### 2.3. Setting and environmental volunteering

Participants independently chose and joined one of three collaborating environmental non-governmental organizations (eNGOs) running community tree nurseries and afforestation projects in Malta and Gozo, participating in group related work alongside other volunteers at the site. These included “*The Grow 10 Trees*” Project and “*ACT Malta*”, which primarily functioned as nursery-based initiatives supporting afforestation efforts, and the “*Green Fingers Club”*, which adopted a broader regenerative and educational approach, including tree adoption schemes, and sustainability-focused initiatives aimed at promoting environmental awareness. Across all organizations, EV sessions, which typically lasted 2-3 hours involved activities tailored to the eNGO and site needs, included seed sowing, tree repotting, planting, soil mixing, weeding and watering. Participants were guided by 1–2 trained staff members and were encouraged to attend at least one session per week, but they could also attend additional sessions when the eNGO schedule allowed. This approach resulted in providing naturalistic within-person variation in EV exposure.

### 2.4. Measures

Well-being, social connectedness and physical activity were measured daily throughout the study. Well-being and social connectedness were assessed by ecological momentary assessment via the m-Path application [34], with a single notification sent each evening between 7pm-10pm. Well-being (e.g., ‘I felt optimistic’) was the mean of four items adapted from the Dysphoria and Well-Being EMA questionnaire [35], while social connectedness (e.g., ‘I have felt connected to friends and/or family’) was the mean of three items adapted from the Watts Connectedness Scale [36]. Both were rescaled to 0–10 and answered with reference to the whole day. The exact items are available in Table S2). To limit daily burden, we retained only the “well-being” items of the former scale (omitting dysphoria items) and the “connectedness to others” dimension of the latter.

Daily physical activity was assessed using daily step counts, measured by a wrist-worn accelerometer (Withings Move) worn continuously on their non-dominant wrist [37]. Step count was chosen as a widely used and interpretable indicator of daily ambulatory physical activity volume, which can be measured continuously in free-living conditions with low participant burden, low cost and acceptable validity for consumer wrist-worn devices [37,38].

eNGO staff logged attendance, activity type and time per session. After the program, each participant completed a 60-minute semi-structured interview (English or Maltese, by the lead author) on the perceived effects of EV on well-being, physical activity and social connectedness, their overall experience in the intervention and learned skills; interviews were audio-recorded, transcribed verbatim and analyzed into MAXQDA 24 using reflexive thematic analysis [39]. All interviews, coding and analysis were conducted by the same researcher (PC).

### 2.5. Analysis

#### 2.5.1. Open Science

The code, dataset and detailed analyzes’ outcomes are openly available on the Open Science Framework portal (https://doi.org/10.17605/OSF.IO/C36QV).

#### 2.5.2. Initial correlations check

Considering the analysis treats social connectedness as a candidate mediator of well-being and the two were measured contemporaneously by adjacent, conceptually close, EMA items, we first examined their within-person discriminant validity by confirmatory factor analysis on person-mean-centered items. A two-factor structure fit substantially better than a one-factor structure, supporting two distinguishable constructs; however, their latent within-person correlation was high (r = 0.86), indicating strong day-to-day co-variation. We therefore interpret any connectedness-related indirect association in the study as an association between psychologically proximal constructs rather than as a formal, temporally ordered, causal chain as first anticipated (i.e., feeling more connected and feeling better may largely reflect the day-experience, rather than one causing the other).

#### 2.5.3. Effect of EV on the three daily outcomes (same day and lagged effects)

Each model included two predictors: EV (binary; 1 on session days, 0 otherwise) representing our exposure of interest, and Day (1…N_i), a within-person time trend that both adjusts the EV effect for gradual change over the program and tests whether outcomes changed across the three months. Following the replicated single-case design, in which each participant is first analyzed as a separate case before results are combined, we proceeded in two stages using R (version 4.6.0; nlme). First, we fitted 24 person-specific generalized least squares models (8 participants × 3 outcomes), each Y ∼ Day + EV with first-order autoregressive residuals (corAR1), yielding person-specific EV effects (β_EV). Second, we pooled the eight β_EV per outcome in a random-effects meta-analysis (REML), reporting the pooled estimate, its 95% CI, and I² as an index of between-person heterogeneity. Carryover to the following day was tested by re-running the same procedure with EV on day t−1 predicting each outcome on day t.

#### 2.5.4. Mediation

We assessed whether the EV → well-being association was mediated through same-day step count and social connectedness using a 1-1-1 parallel multilevel mediation model (random intercepts and EV slopes, AR1 residuals) [40]. This assessed whether either mediator partly explained the EV–well-being association. Both mediators were person-mean-centered before entering the outcome equation, so that b paths reflect within-person covariance [41]. The two candidate mediators differ in their temporal relationship to the outcome: step count accumulates continuously across the day and therefore mostly precedes the single early-evening well-being rating, whereas social connectedness was captured by the same evening EMA prompt as well-being and is thus measured contemporaneously with it. Confidence intervals for indirect effects used Monte Carlo simulation (10,000 draws; [42]). To test whether the contemporaneous indirect association reflected a temporally ordered process, we refitted a lagged specification: connectedness on day t−1 predicting well-being on day t, adjusting for well-being on day t−1. We did not apply an equivalent lag to step count, since its temporal precedence relative to the outcome is already established by measurement design rather than requiring a statistical test; instead, the robustness of the step-count indirect effect was assessed via the single-mediator sub-model reported below.

## 3. Results

### 3.1. Participants, exposure and adherence

Eight participants completed the 3-month intervention, contributing 794 person-days (mean 99 days per participant; range 95–100) and 102 EV sessions (median per participant 12, range 8–26). The participants who completed the study (three men, five women) were aged 33–62 years (M = 42.9); five held a university degree, and six of eight earned €1,000–1,999 monthly. EMA compliance averaged 96% across well-being and connectedness items, while wrist-worn accelerometer compliance was 98%. Table 1 reports each participant’s involvement in environmental volunteering. Additional socio-demographic information is provided in supplemental materials (Table S4).

**Table 1.** Overview of participation levels in environmental volunteering.

| **Participant** | **1** | **2** | **3** | **4** | **5** | **6** | **7** | **8** |
|---|---|---|---|---|---|---|---|---|
| **Total attended sessions** | 13 | 12 | 12 | 26 | 12 | 10 | 8 | 8 |
| **Average duration for each session** | 2 hours | 2 hours | 2 hours | 2 hours | 2 hours | 2.5 to 3 hours | 2 hours | 2 hours |
| **Total duration of EV** | 26 hours | 24 hours | 24 hours | 52 hours | 24 hours | 27.5 hours | 16 hours | 16 hours |
| **Type of activities** | Soil mixing/ tree repotting | Soil mixing/ tree repotting | Tree repotting (mainly sitting) | Soil mixing / moving pots | Tree repotting (mainly sitting) | Weeding & watering | Tree repotting | Tree repotting & moving pots |

### 3.2. Effect of EV on daily well-being, social connectedness and physical activity

None of the three outcomes showed a statistically significant overall time trend (effect of Day), indicating no systematic change in well-being, social connectedness or step count across the three-month program. EV-session days, however, were associated with higher values than non-session days in most participants: well-being in 8/8 (CI excluding zero in 7/8), social connectedness in 8/8 (6/8), and step count in 5/8 (4/8) (refer to Figure 1). Pooled in the random-effects meta-analysis, EV-session days were associated with an increase of +0.80 points (0-10 scale) on well-being (95% CI [0.51, 1.08]; I² = 46%) and +0.64 points of social connectedness (95% CI [0.46, 0.81]; I² = 8%). The pooled association with step count was +1063 steps and not statistically significant ([−8, 2134]) with high heterogeneity (I² = 84%) — positive and substantial in some participants, null or negative in others (Figure 1).

**Figure 1.**
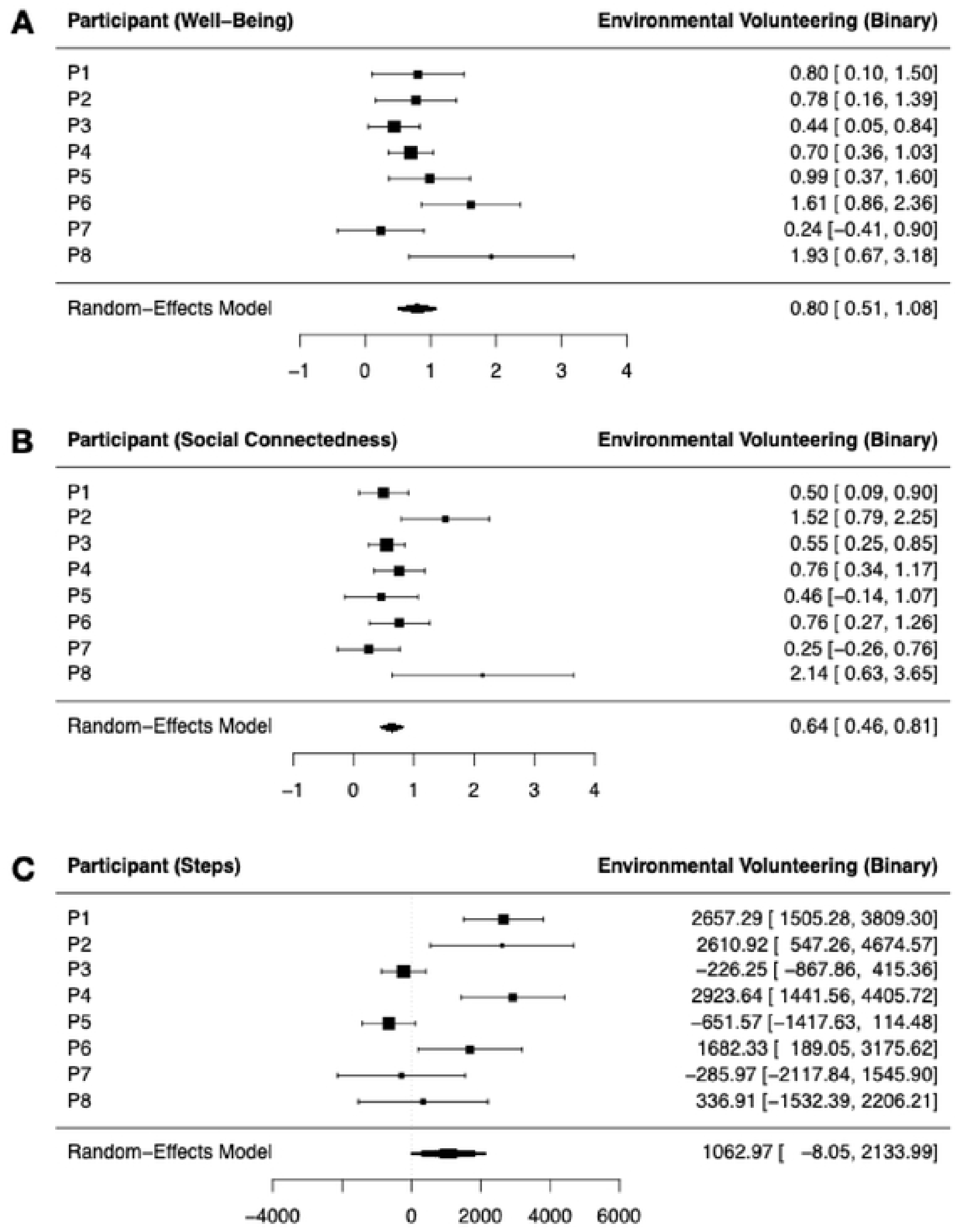
Forrest plots of the individual associations and meta-analyzes

EV sessions were not statistically significantly associated with next day, well-being (pooled EV_{t−1} effects: −0.05 [−0.30, 0.19]) or social connectedness (−0.07 [−0.26, 0.11]), but negatively associated with next day step count (−746 [−1143, −350]), a decrease that, unlike the same-day increase, was highly consistent across participants (I² = 2%).

### 3.3. Within-person mediation: social connectedness and physical activity as candidate mediators of the EV → well-being association

We then tested whether the EV → well-being association was statistically mediated through same-day step count and social connectedness (Figure 2). The total EV effect on well-being was c = +0.88 [0.55, 1.21]. With both mediators included, the residual direct effect fell to c′ = +0.20 [−0.11, 0.51], its CI crossing zero, with two asymmetric indirect paths: a substantial association via social connectedness (a₂·b₂ = +0.63 [0.30, 0.95]) and a smaller one via step count (a₁·b₁ = +0.09 [0.01, 0.19]). The total indirect effect was +0.72 [0.38, 1.05].

**Figure 2.**
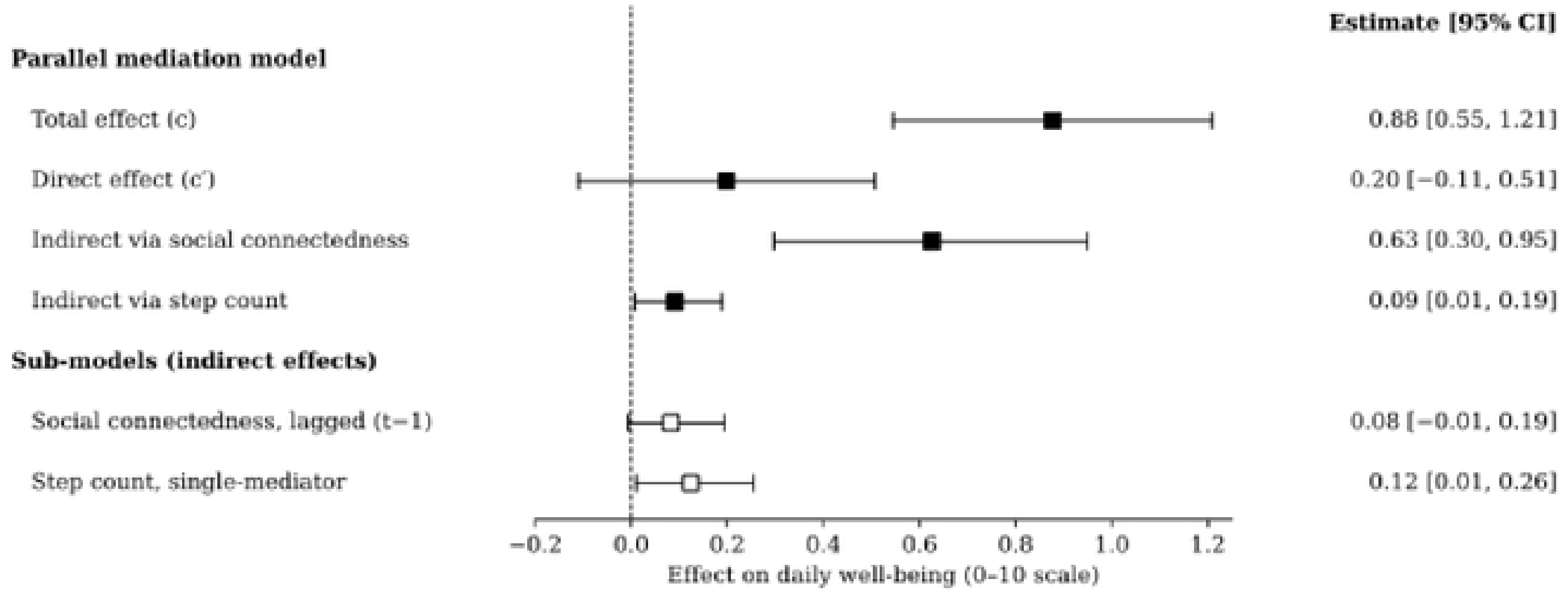
Total, direct and indirect effects of EV-session days on daily well-being (0–10 scale). *Note.* Filled squares: 1-1-1 parallel mediation model; open squares: indirect effects from the lagged social-connectedness and single-mediator step-count sub-models. Bars show 95% CIs (Monte Carlo for indirect effects).

Under the lagged specification (EV_{t−1} → social connectedness_{t−1} → well-being_t), the indirect association via connectedness fell to +0.08 [−0.01, 0.19]. We therefore characterize this pathway as a within-person concurrent association between proximal constructs rather than causal mediation. In the single-mediator model restricted to step count, the indirect effect was +0.12 [0.01, 0.26], its CI still excluding zero.

### 3.4. Qualitative themes

Reflexive thematic analysis of the post-intervention interviews (see interview guide in the supplemental material) for yielded five themes, detailed with sub-themes and illustrative quotes in Table 2: well-being benefits of nature engagement (calmness, stress relief and accomplishment), physical activity (movement during volunteering), social connectedness and belonging (companionship and group participation) nature connectedness (feeling close to and caring for nature), and education and learned skills (knowledge and practical abilities). Their relative prominence mirrored the quantitative pattern: social connectedness and sense of belonging was the most consistently and emphatically discussed theme, echoing its role as the dominant concurrent correlate of well-being, whereas physical activity was described mainly in instrumental terms (tree repotting, soil mixing & digging, watering, wheelbarrow transport) rather than as a source of psychological benefit, consistent with its smaller mediating role. Nature connectedness emerged spontaneously and consistently across all participants despite not being probed. Education and learned skills, and broader improvements in mood, sleep and sense of accomplishment, were also described but fell outside the pre-specified mediators.

**Table 2.**
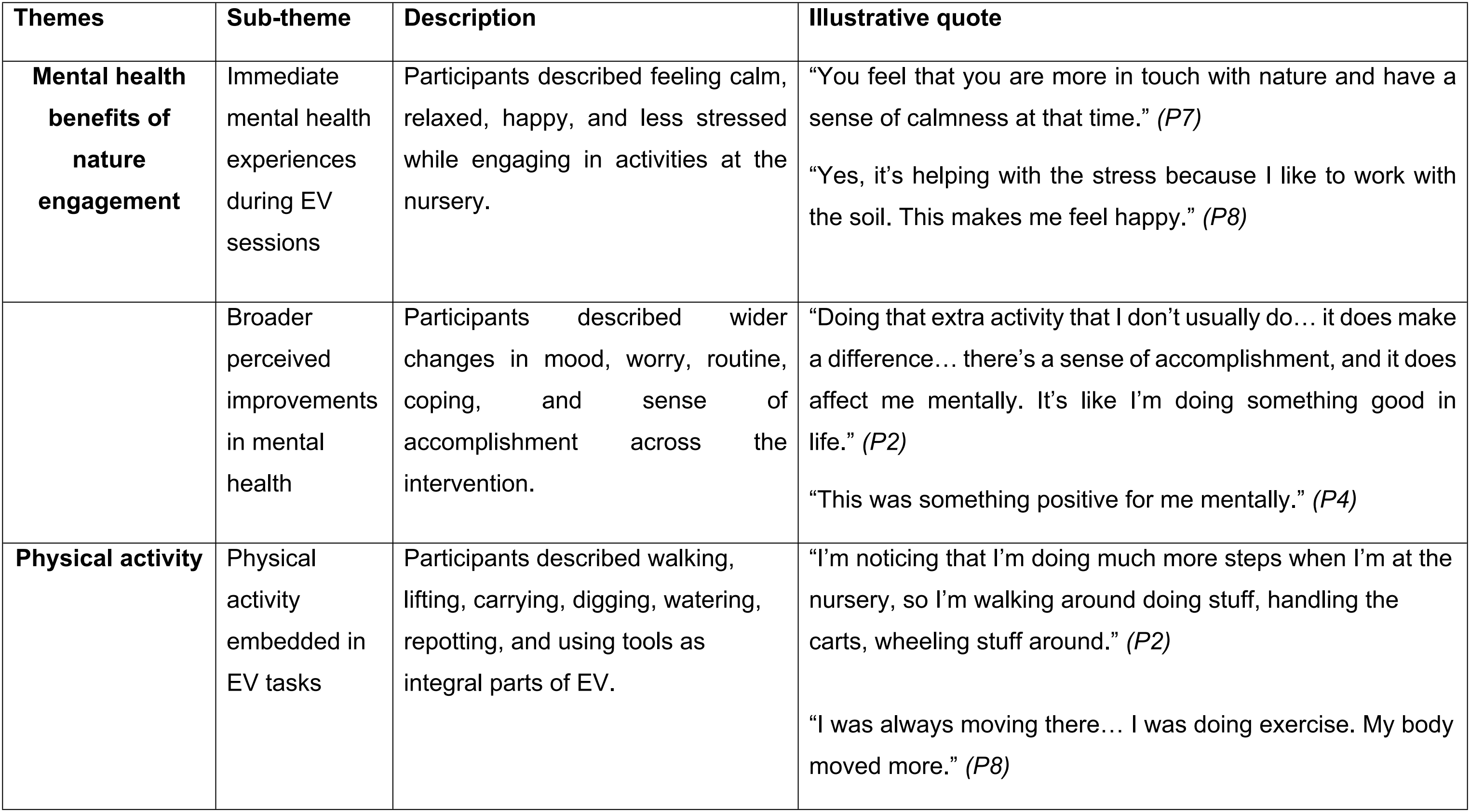
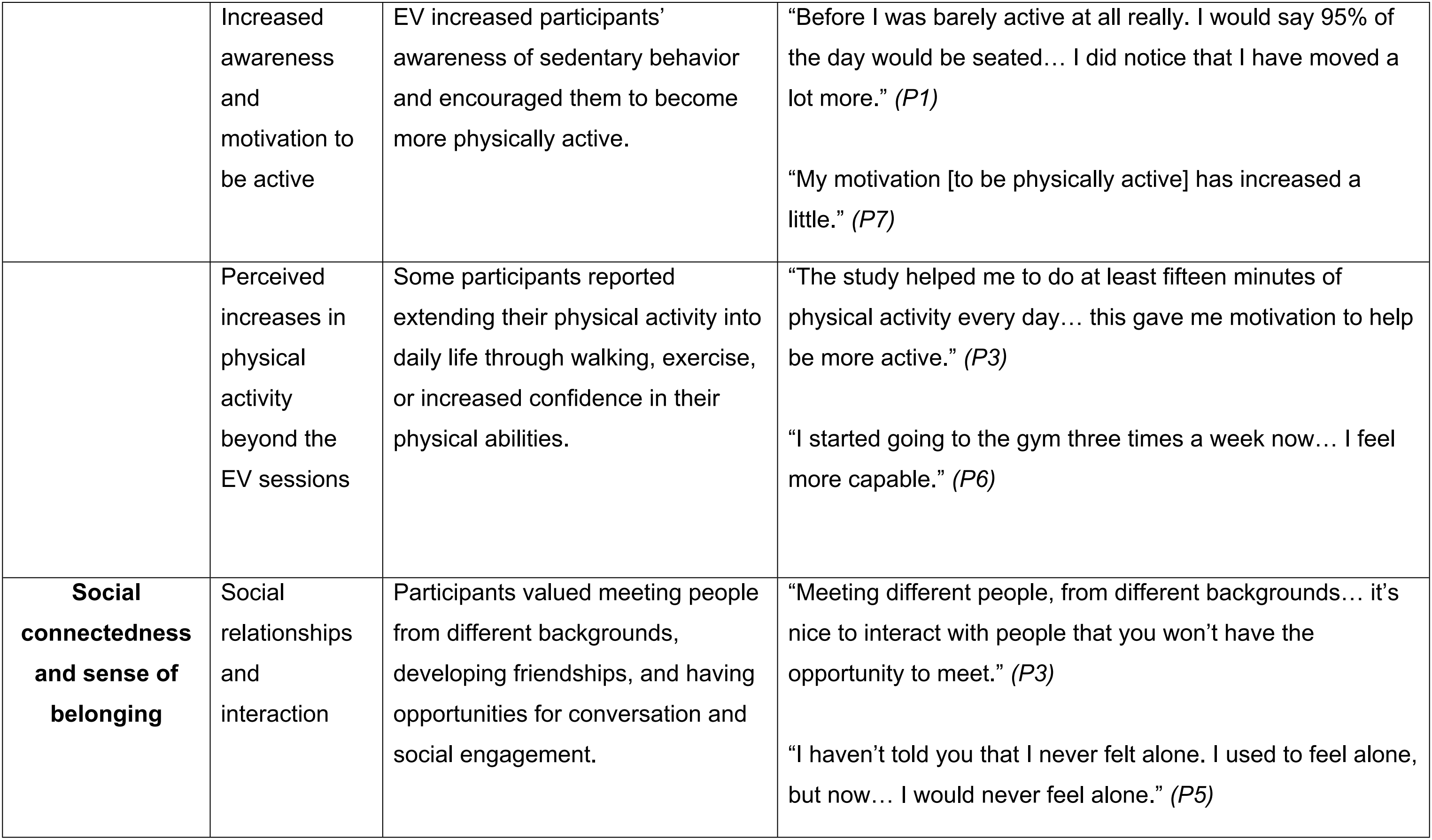
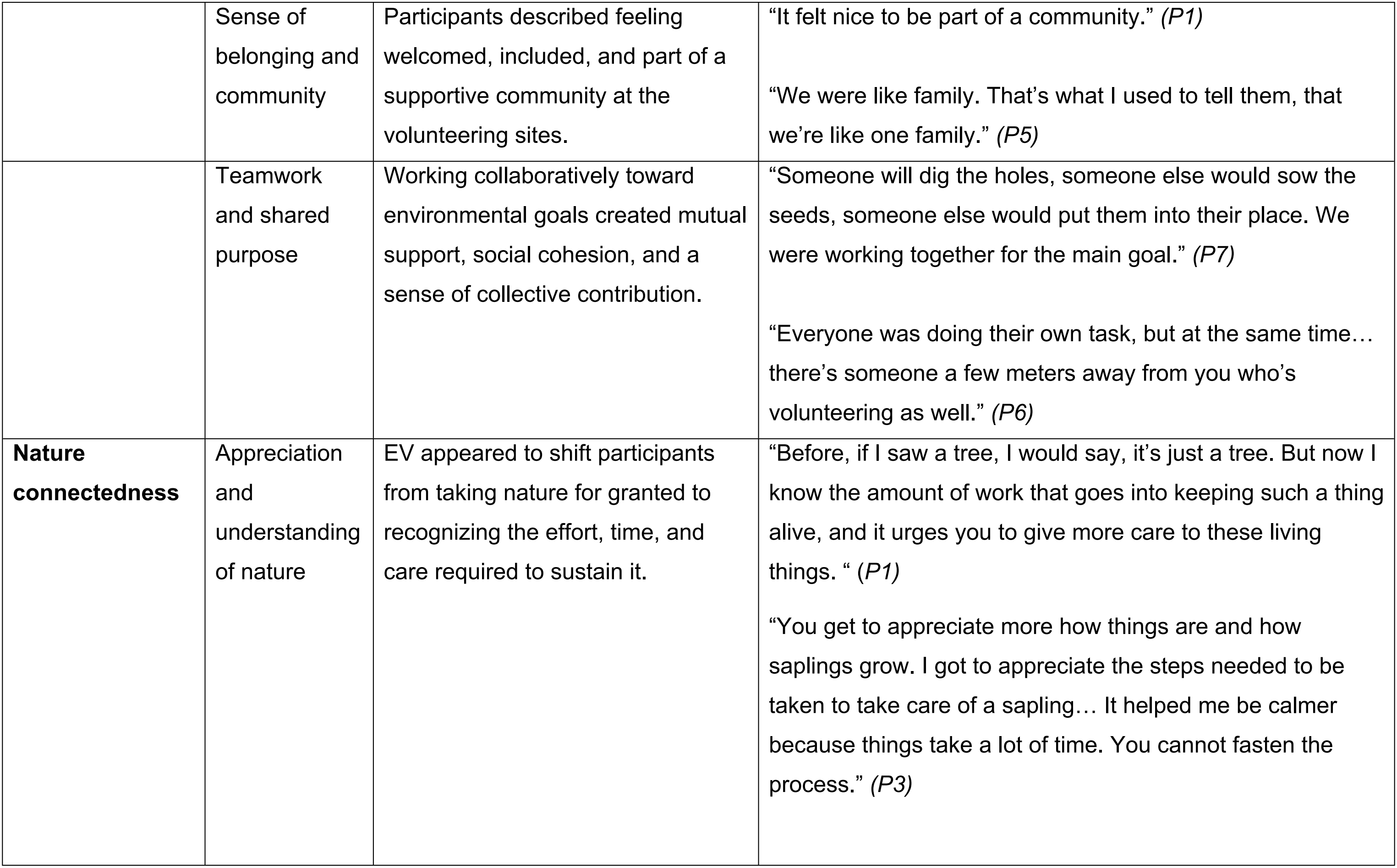
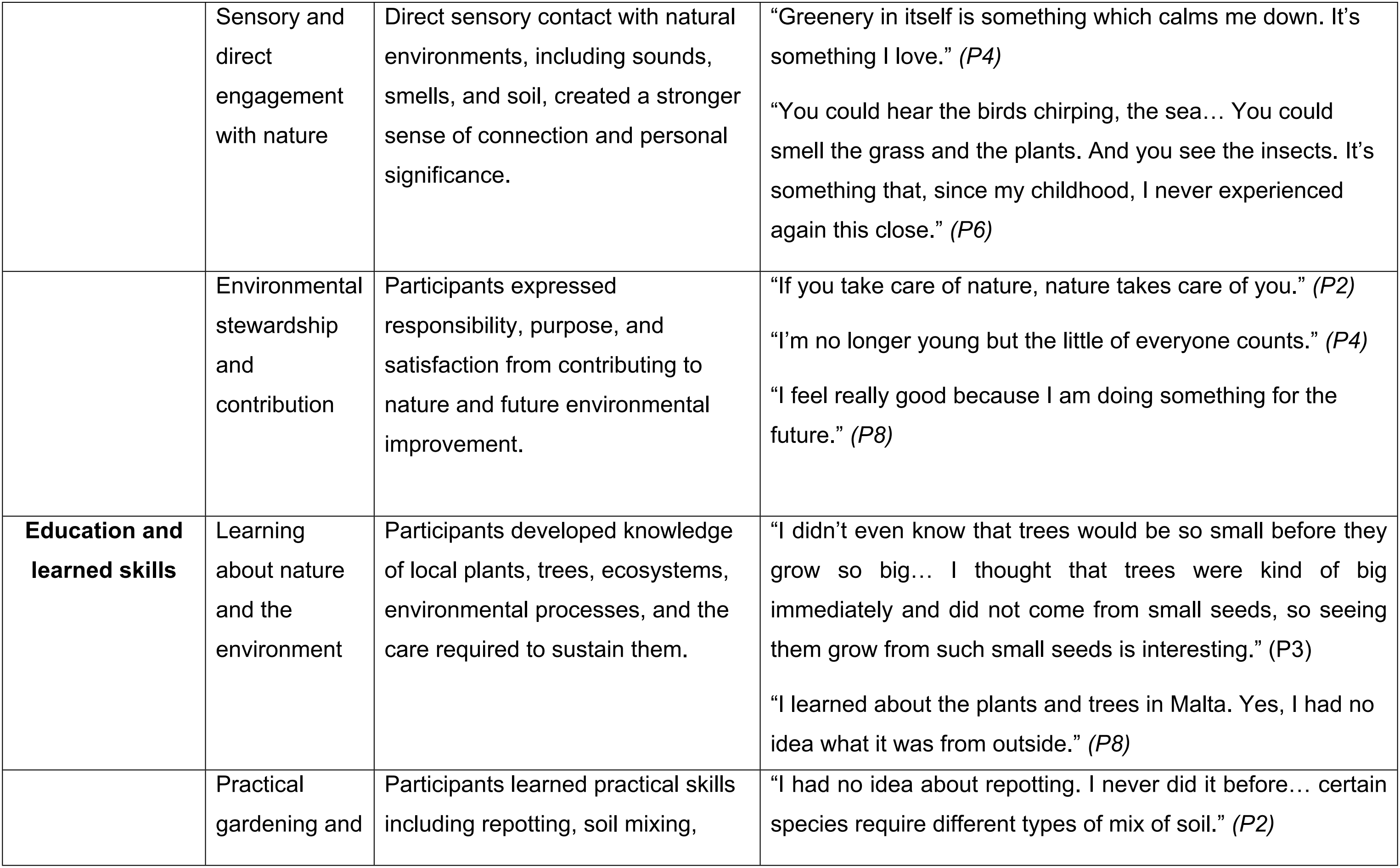
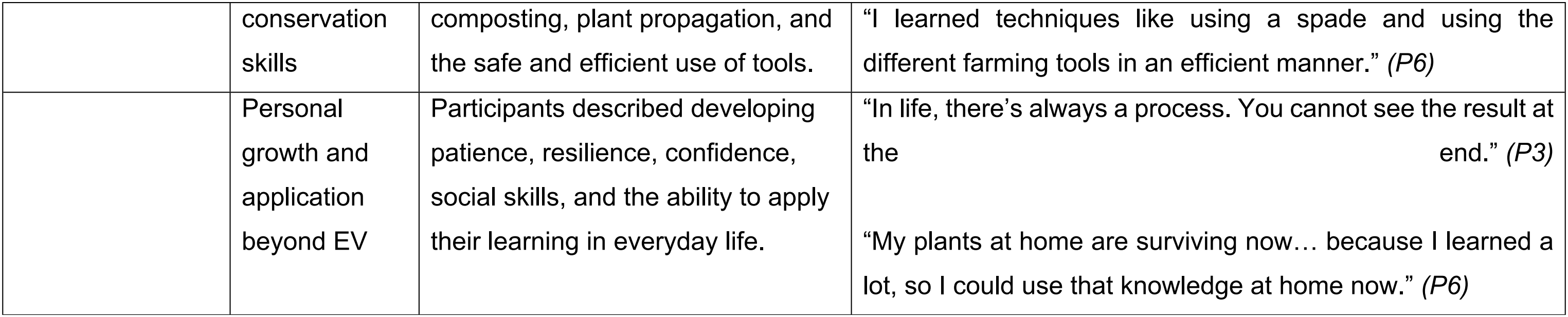
The perceived experiences of participants and outcomes of environmental volunteering.

| **Themes** | **Sub-theme** | **Description** | **Illustrative quote** |
|---|---|---|---|
| **Mental health benefits of nature engagement** | Immediate mental health experiences during EV sessions | Participants described feeling calm, relaxed, happy, and less stressed while engaging in activities at the nursery. | “You feel that you are more in touch with nature and have a sense of calmness at that time.” *(P7)*<br>“Yes, it’s helping with the stress because I like to work with the soil. This makes me feel happy.” *(P8)* |
|  | Broader perceived improvements in mental health | Participants described wider changes in mood, worry, routine, coping, and sense of accomplishment across the intervention. | “Doing that extra activity that I don’t usually do… it does make a difference… there’s a sense of accomplishment, and it does affect me mentally. It’s like I’m doing something good in life.” *(P2)*<br>“This was something positive for me mentally.” *(P4)* |
| **Physical activity** | Physical activity embedded in EV tasks | Participants described walking, lifting, carrying, digging, watering, repotting, and using tools as integral parts of EV. | “I’m noticing that I’m doing much more steps when I’m at the nursery, so I’m walking around doing stuff, handling the carts, wheeling stuff around.” *(P2)*<br>“I was always moving there… I was doing exercise. My body moved more.” *(P8)* |
|  | Increased awareness and motivation to be active | EV increased participants’ awareness of sedentary behavior and encouraged them to become more physically active. | “Before I was barely active at all really. I would say 95% of the day would be seated… I did notice that I have moved a lot more.” *(P1)*<br>“My motivation [to be physically active] has increased a little.” *(P7)* |
|  | Perceived increases in physical activity beyond the EV sessions | Some participants reported extending their physical activity into daily life through walking, exercise, or increased confidence in their physical abilities. | “The study helped me to do at least fifteen minutes of physical activity every day… this gave me motivation to help be more active.” *(P3)*<br>“I started going to the gym three times a week now… I feel more capable.” *(P6)* |
| **Social connectedness and sense of belonging** | Social relationships and interaction | Participants valued meeting people from different backgrounds, developing friendships, and having opportunities for conversation and social engagement. | “Meeting different people, from different backgrounds… it’s nice to interact with people that you won’t have the opportunity to meet.” *(P3)*<br>“I haven’t told you that I never felt alone. I used to feel alone, but now… I would never feel alone.” *(P5)* |
|  | Sense of belonging and community | Participants described feeling welcomed, included, and part of a supportive community at the volunteering sites. | “It felt nice to be part of a community.” *(P1)*<br>“We were like family. That’s what I used to tell them, that we’re like one family.” *(P5)* |
|  | Teamwork and shared purpose | Working collaboratively toward environmental goals created mutual support, social cohesion, and a sense of collective contribution. | “Someone will dig the holes, someone else would sow the seeds, someone else would put them into their place. We were working together for the main goal.” *(P7)*<br>“Everyone was doing their own task, but at the same time… there’s someone a few meters away from you who’s volunteering as well.” *(P6)* |
| **Nature connectedness** | Appreciation and understanding of nature | EV appeared to shift participants from taking nature for granted to recognizing the effort, time, and care required to sustain it. | “Before, if I saw a tree, I would say, it’s just a tree. But now I know the amount of work that goes into keeping such a thing alive, and it urges you to give more care to these living things. “ (*P1)*<br>“You get to appreciate more how things are and how saplings grow. I got to appreciate the steps needed to be taken to take care of a sapling… It helped me be calmer because things take a lot of time. You cannot fasten the process.” *(P3)* |
|  | Sensory and direct engagement with nature | Direct sensory contact with natural environments, including sounds, smells, and soil, created a stronger sense of connection and personal significance. | “Greenery in itself is something which calms me down. It’s something I love.” *(P4)*<br>“You could hear the birds chirping, the sea… You could smell the grass and the plants. And you see the insects. It’s something that, since my childhood, I never experienced again this close.” *(P6)* |
|  | Environmental stewardship and contribution | Participants expressed responsibility, purpose, and satisfaction from contributing to nature and future environmental improvement. | “If you take care of nature, nature takes care of you.” *(P2)*<br>“I’m no longer young but the little of everyone counts.” *(P4)*<br>“I feel really good because I am doing something for the future.” *(P8)* |
| **Education and learned skills** | Learning about nature and the environment | Participants developed knowledge of local plants, trees, ecosystems, environmental processes, and the care required to sustain them. | “I didn’t even know that trees would be so small before they grow so big… I thought that trees were kind of big immediately and did not come from small seeds, so seeing them grow from such small seeds is interesting.” (P3)<br>“I learned about the plants and trees in Malta. Yes, I had no idea what it was from outside.” *(P8)* |
|  | Practical gardening and conservation skills | Participants learned practical skills including repotting, soil mixing, composting, plant propagation, and the safe and efficient use of tools. | “I had no idea about repotting. I never did it before… certain species require different types of mix of soil.” *(P2)*<br>“I learned techniques like using a spade and using the different farming tools in an efficient manner.” *(P6)* |
|  | Personal growth and application beyond EV | Participants described developing patience, resilience, confidence, social skills, and the ability to apply their learning in everyday life. | “In life, there’s always a process. You cannot see the result at the end.” *(P3)*<br>“My plants at home are surviving now… because I learned a lot, so I could use that knowledge at home now.” *(P6)* |

## 4. Discussion

To our knowledge, this is among the first studies to quantify the associations of EV with well-being at a daily, within-person resolution. Well-being and social connectedness were higher on EV-session days than on non-session days in all eight participants, with confidence intervals excluding zero in most, indicating that EV’s benefits are detectable on the day of volunteering. This extends prior evidence, largely based on pre–post comparisons over weeks or months [5–8] and aligns with reviews [20,43] a qualitative study [44] and an experimental pre-post study [45] reporting mood and connectedness benefits of nature contact. Step count, by contrast, was significantly higher in some participants but not in others (I² = 84%), suggesting that EV’s psychosocial benefits are more consistent across individuals than its effect on physical activity.

Social connectedness carried the largest indirect association, and interviews converged on the same pathway where belonging, reduced loneliness and teamwork toward a shared goal were the most consistently described benefits. One explanation is that EV directly satisfies relatedness, a basic psychological need closely tied to well-being [46], and that adults with low-to-moderate mental well-being, who might face specific barriers to social participation, have more to gain from it. However, connectedness and well-being were rated in the same evening prompt and co-varied strongly within persons (latent r = 0.86), and the indirect association shrank to near zero when connectedness was lagged by one day. The social pathway may thus partly reflect a shared daily experience, feeling connected and feeling well on the same good day, rather than a sequence in which one cause the other. Its causal role therefore remains, so far, inconclusive; designs that measure social contact and well-being at separate moments are needed to resolve it.

The physical activity pathway was smaller but temporally better ordered where steps accumulate across the day before the evening rating, making this indirect association, though modest, a defensible mechanism of action. The small effect size of this indirect association may have several explanations. Interviews described physical activity mainly in instrumental terms, and activity performed as a task rather than for leisure is less consistently linked to mental health [47]. Step count also misses largely non-ambulatory efforts such as digging, lifting or repotting, so this pathway may be underestimated. Finally, the same-day increase in steps was heterogeneous, whereas the next-day decrease (−746 steps) was highly consistent across participants (I² = 2%), suggesting that some of the activity gained on session days was offset the following day, possibly through fatigue or muscle soreness, which some participants mentioned. If confirmed, EV alone may not raise overall physical activity, and individually tailored approaches, for example adapting task intensity or planning recovery, may be needed to obtain durable gains.

Neither mediator fully accounted for the EV–well-being association. Nature connectedness was not assessed in the daily measures, and the interview guide did not target it. However, it arose in the interviews without prompting, which suggests it may be an unmeasured pathway. It is nonetheless a plausible candidate for this residual direct effect and should be tested in future quantitative studies. Participants also described benefits extending beyond session days, such as better mood, calmness and sense of accomplishment, whereas the daily data showed no next-day carry-over or program level trend in well-being. These retrospective accounts may reflect global appraisals of the experience, or cumulative changes too diffuse to be detected with quantitative analyzes.

This study has limitations consistent with its pilot status. With eight participants, generalizability is limited and between-person variability in the indirect associations could not be estimated reliably, although dense daily sampling (794 person-days) supported reasonably precise within-person estimates. There was no non-volunteering comparator; the absence of a time trend argues against simple regression to the mean, but unmeasured time-varying factors cannot be excluded. Participants were volunteers who chose their eNGO, and their motivation may not reflect that of less engaged populations. Step count captured only part of EV’s physical demands, and nature connectedness, sense of purpose and biological correlates were not measured daily. Although well-being did not change across the program, there was no longer term change to decompose; whether repeated session-day effects accumulate over time remains to be tested. Additionally, the Maltese setting is distinctive, and these patterns should be replicated elsewhere.

## 5. Conclusion

In this pilot, EV was associated with better same-day well-being and social connectedness. The larger pathway, through social connectedness, was measured concurrently with well-being and cannot yet be read causally, whereas the smaller step-count pathway was better temporally ordered but heterogeneous and partly offset the following day. By examining, for the first time at a daily within-person resolution, how EV relates to well-being, this pilot offers initial evidence that its benefits are already felt on the day of volunteering and are carried mainly by social connectedness. It also points to nature connectedness as a promising pathway to test in future confirmatory studies.

## Data Availability

The minimal dataset underlying the findings of this study, together with the analysis code and supporting materials, is openly available through the Open Science Framework (OSF) repository at https://doi.org/10.17605/OSF.IO/C36QV.

## Acknowledgments

Paul Calleja acknowledges financial support from the Tertiary Education Scholarship Scheme (TESS).

We acknowledge support from the Grant CEX2023-0001290-S funded by MCIN/AEI/ 10.13039/501100011033, and the support from the Generalitat de Catalunya through the CERCA Programme.

Guillaume Chevance has been awarded with the grant RYC2021-033537-I, supported by MCIN/AEI/10.13039/501100011033 and by the European Union ‘NextGenerationEU’/PRTR”; and from the Ministry of Research and Universities of the Government of Catalonia (2021 SGR 01563).

Ujué Fresán acknowledges support from the Grant CEX2023-0001290-S funded by MCIN/AEI/<u>10.13039/501100011033</u>; from the Generalitat de Catalunya through the CERCA Programme; from Daniel y Nina Carasso Foundation, through the Daniel Carasso postdoctoral fellowship; the Ramon y Cajal grant (RYC 2023-044634-I) funded by the Spanish Ministry of Science and Innovation; and AGAUR (Generalitat de Catalunya) to the Consolidated Research Group ‘Sustainability in Biosystems’ (No.Ref. 2021 SGR 01568).

We sincerely thank all participants for their time and engagement. We are also grateful to Dar Kenn Għal Saħħtek for helping recruit participants, hosting initial meetings, and arranging medical support for weight and height measurements. Thanks are extended to the Grow 10 Trees Project, ACT Malta, and the Green Fingers Club for hosting the environmental volunteering sessions.

The funders had no role in study design, data collection and analysis, decision to publish, or preparation of the manuscript.

## Appendix A. Supplementary material

The following is the Supplementary data, including tables, figures and the interview guide mentioned in this article: https://doi.org/10.17605/OSF.IO/C36QV

